# The invisible burden: psychosocial experiences of adults living with sickle cell disease in Ghana. A qualitative phenomenological study

**DOI:** 10.64898/2026.12.04.26369413

**Authors:** Augustine Amoah, Kenneth Afful Adjei, Ba-Etilayoo Atinga, Albert Henyo

## Abstract

**Background:** Sickle cell disease (SCD) is a lifelong inherited condition, and more children in Ghana now survive into adulthood. Evidence on how adults live with its social and emotional effects is limited. We explored the psychosocial experiences of adults living with SCD in Ghana.

**Methods:** We conducted a qualitative descriptive phenomenological study at a teaching hospital. Nine adults (five women and four men) were purposively sampled for maximum variation and took part in semi-structured interviews in English or a local language between 27 September and 29 October 2026. Data were analysed using reflexive thematic analysis, with member checking, peer debriefing and an audit trail.

**Results:** Four themes described participants’ psychosocial experiences. In “You will die soon”, eight of nine had heard that people with SCD die young, from neighbours, relatives and sometimes health workers; beliefs about fragility excluded some from school activities, and four reported spiritual explanations of the illness. In Secrecy as armour, eight limited who knew their diagnosis and three disguised hospital admissions; concealment protected them from rejection but caused stress and isolation. In Love, marriage and the genotype question, five described relationships that ended after disclosure, three used genotype testing to choose partners, and two women feared dying in pregnancy. In Left behind, participants missed social events, five felt like a burden to their families, and most felt that their peers had moved ahead.

**Conclusions:** Stigma, concealment and fear shaped relationships, family life and the sense of the future of adults with SCD. Adult SCD services in Ghana should include psychological and genetic counselling, anti-stigma education involving families, schools and health workers, and respectful care. Larger studies should test these findings in other settings.

## Introduction

Sickle cell disease (SCD) is an inherited disorder of haemoglobin and a major public health problem in Ghana and across sub-Saharan Africa [1,2]. Roughly 2% of Ghanaian newborns, about 15,000 infants a year, are born with the disease [3]. Mortality in early childhood has historically been high in Africa, and one commentary estimated that without intervention up to 90% of people with SCD would not reach 18 years of age [4]. As care improves, more children survive into adulthood, although life expectancy in Ghana remains unquantified [3]. Adulthood brings new challenges. Adults with SCD describe chronic pain and fatigue, effects on family life, work and education, and isolation [5], and clinic series from Korle-Bu Teaching Hospital document complications such as avascular necrosis, priapism and leg ulcers [3]. Alongside the physical burden, studies from Africa describe stigma. In Cameroon, Ghana and Tanzania, people with SCD, their caregivers and health workers described social discrimination, implicit bias, pity and isolation, driven by beliefs in curses and witchcraft, beliefs that people with SCD die young, frequent hospitalisation and physical features [6]. Young adults in Accra described exclusion, loss of status and internalised stigma [7], adults in Kumasi described isolation, fear of disclosure and bullying [8], and studies in Lagos and Dar es Salaam described discrimination, relationships ending after disclosure, and, in Lagos, suicidal thoughts [9,10].

Ghanaian research on the psychological health of adults with SCD has been mostly quantitative. Studies at Korle-Bu and other hospitals have measured symptom scores, positive mental health and coping, with mixed results [11,12,13]. The qualitative Ghanaian studies we found concerned young adults in Accra and adults in Kumasi [7,8]. We found none from the setting of this study, and little is known about how adults deal with disclosure, relationships, family expectations and the fear of being left behind, or how concealment is experienced in everyday life.

We therefore explored the psychosocial experiences of adults living with SCD in Ghana. This paper reports the psychosocial findings of a wider study that also examined career disruption, quality of life and coping strategies, which are reported separately.

## Materials and methods

### Ethics statement

Ethical approval was obtained from the Research and Development Committee of the study hospital (26 September 2026) before data collection began. All participants gave written or thumbprint informed consent after the aims, voluntary participation, confidentiality and the right to withdraw without effect on their care had been explained. Participants are identified only by codes (P1 to P9). Digital files were encrypted and stored on password-protected devices accessible only to the research team. Because discussing illness experiences could cause distress, a free referral pathway to clinical psychologists in the hospital’s Mental Health Unit was available, and it was used for participants who showed distress.

### Study design

We used a qualitative design with a descriptive phenomenological approach [14] to explore how adults describe living with SCD. The analysis followed reflexive thematic analysis [15,16,17]. The study is reported according to the Consolidated Criteria for Reporting Qualitative Research (COREQ).

### Setting

The study took place at a tertiary teaching and referral hospital in Ghana. Its adult clinics see adults with SCD for routine follow-up and hydroxyurea therapy, and its emergency service treats vaso-occlusive crises.

### Participants and sampling

Adults aged 18 years or more with laboratory-confirmed SCD (HbSS, HbSC or HbSβ-thalassaemia) who had lived in the hospital’s catchment area for at least 12 months and could give informed consent in English or a local language were eligible. People in an acute pain crisis, with a severe infection or life-threatening complication, or with a severe cognitive or psychiatric condition that prevented participation in an interview were excluded. We used purposive sampling with maximum variation [18], seeking variation in age, gender, education, work, genotype and marital status. Ten adults were approached, nine agreed to take part, and nine were interviewed. Sample size was guided by data saturation, judged to have been reached when no new codes emerged in the last interviews, and by information power [19]. Saturation in relatively homogeneous samples has been reported at 9 to 17 interviews [20], so nine interviews falls within this range, at its lower bound.

### Data collection

Data were collected through face-to-face, semi-structured interviews between 27 September and 29 October 2026. The interview guide was developed from the study objectives and the literature. Its psychosocial section was informed by stigma and social-functioning constructs from a sickle cell stigma scale [21] and the Social Functioning Impact domain of the Adult Sickle Cell Quality of Life Measurement System (ASCQ-Me) [22]; these instruments were used as conceptual sources and were not administered. The guide used open-ended questions and prompts and covered disclosure and clinical history, stigma and isolation, education and work, finances, psychological well-being, and coping. It was pre-tested with three patients from another hospital, whose data were not included.

Interviews were held in private consultation rooms in the clinic area and lasted 45 to 60 minutes. They were conducted in English or a local language according to participants’ preference: seven in English and two in the local language. All interviews were audio-recorded with consent and transcribed verbatim, and field notes were kept. The interviews in the local language were transcribed and translated into English, and the transcripts were checked by a professionally trained linguist to confirm that the audio had been accurately transcribed. The interviews were conducted by the first author, a male Bachelor of Science in Nursing (BSN) student with training in qualitative methods. He had no prior relationship with any participant, and no one else was present during the interviews.

### Data analysis

We analysed the data using reflexive thematic analysis [15,16,17]. The phases, which were recursive, were: familiarisation through repeated reading of the transcripts; systematic coding across the dataset; collating codes into candidate themes; reviewing the themes against the transcripts; defining and naming the themes; and writing the report. Coding was inductive. The first author coded all of the transcripts. The other authors reviewed the codes and themes against the transcripts, and differences were discussed until the authors reached agreement. Coding was done manually and no software was used. Quotations are reproduced as spoken, with minor omissions marked by ellipses.

### Trustworthiness and reflexivity

We followed Lincoln and Guba’s criteria of credibility, transferability, dependability and confirmability [23]. Credibility was supported by member checking, in which participants were given the opportunity to verify the interpretation of their transcripts [24], and by peer debriefing and prolonged engagement at the study site. Transferability cannot be proven by the researcher, so it was supported by detailed description of the setting and participants, which allows readers to judge whether the findings apply to other settings. Dependability was supported by an audit trail of transcripts, coding frameworks and analytic decisions, and confirmability by a reflexive journal in which the researcher recorded his assumptions and responses during interpretation.

## Results

### Characteristics of the participants

Participants were adults, five women and four men, with a range of ages and of educational and work backgrounds. Six reported HbSS, two HbSC and one reported the genotype ‘‘SF’’. They differed in when their diagnosis was made and in how often they had crises, which ranged from a single admission in total to about 20 a year. Table 1 summarises these characteristics. To protect participants from identification, we report characteristics at group level only, and we do not give individual ages, education, occupations or medical histories.

**Table 1.** Characteristics of the participants (n = 9)

| Characteristic | n |
|---|---|
| Women | 5 |
| Men | 4 |
| HbSS | 6 |
| HbSC | 2 |
| "SF" (as reported by the participant) | 1 |
| Interviewed in English | 7 |
| Interviewed in a local language | 2 |

### Overview of themes

Four themes described the participants’ psychosocial experiences. They are shown in Table 2 and presented in turn.

**Table 2.** Themes and sub-themes.

| Theme | Sub-themes |
|---|---|
| Theme 1: “You will die soon”: myths, labels and exclusion | • Early-death and fragility narratives<br>• Exclusion from play and activities<br>• Spiritual explanations and competing healing routes |
| Theme 2: Secrecy as armour | • Selective disclosure<br>• Hiding hospital admissions<br>• The cost of concealment |
| Theme 3: Love, marriage and the genotype question | • Rejection by partners and families<br>• Screening for genotype compatibility<br>• Fear of pregnancy and childbearing |
| Theme 4: Left behind | • Loneliness and missed events<br>• Feeling like a burden<br>• Watching peers move ahead |

### Theme 1: “You will die soon”: myths, labels and exclusion

Almost every participant had met the belief that people with SCD die young. Eight of the nine said they had heard it, and only P3 said he had heard no hurtful comments. The belief came from neighbours, peers, relatives and, in some accounts, from health workers. It was often joined to the idea that people with SCD are fragile and always sick.

> “Some will even start saying words like You are a sickler. You will die soon. Even when carrying out simple tasks, they see you as very fragile, and others distance themselves from you.” (P4)

For some participants the message came from people closest to them. P4 recalled that a parent “used to address me as half a human being because I wouldn’t live long” (P4). P7 recalled being told as a child by a health worker that she “shouldn’t say that I’m a sickler, if not I will die” (P7), and seeing the person who took her to hospital cry because people with SCD would not live long. She then grew up expecting to die young:

“So, in growing up, I thought I was not going to make up to 35.” (P7) P7 said that the prediction still crossed her mind as an adult. Others reported the same message in plainer terms: “They said I would die, I can’t marry and have children” (P8), and “People often label sickle cell patients as weak, unable to live long, and are always sick so you hear people calling you a sickler” (P6). P2 rejected the belief as “invalid” (P2) but had still heard it.

P9 heard the same message from a relative. As a teenager, she overheard a relative tell a parent not to spend much money on her because she would die young, and that the parent “wouldn’t benefit from my education” (P9). She was “very sad and even wonder why I was born in the first place” (P9). She had also heard that “people with sickle cell can’t give birth because they can die in the process” (P9). She later said that her parents “thought I would die early, so they didn’t invest in my education any more” (P9).

Misunderstanding of how SCD is transmitted also appeared. P5 described a friend who hesitated to share a drink with her and asked whether the disease could spread through saliva, cuts or the air.

### Exclusion from play and activities

Fragility beliefs had practical consequences, especially at school. P1, P7, P8 and P9 each described being kept out of games or physical activities, mostly by people who assumed they were too weak.

> “nobody wanted me in their team simply because they assumed I was fragile and not strong enough to play. So I had to stand sadly as a spectator while I watch the rest of my class play.” (P1)

P8 described a similar moment at school, when “I was asked to go and sit” (P8), and P7 said that “when it’s time for swimming, you can’t do that” (P7). For P1, the football match was the point at which he decided to keep his diagnosis secret (see Theme 2).

P9 was not allowed to take part in the practical physical education lessons at school, and stayed in class rather than watch the others play. She described it as better to stay in class “than see them play while I stand there idle, watching them” (P9). At an earlier stage of school, none of her friends wanted to play with her because they thought she would easily be hurt.

### Spiritual explanations and competing healing routes

Four participants reported that their illness had been explained in spiritual terms (P4, P6, P8 and P9). The other five said it had not. P6 said people “associate it with witchcraft” (P6), and described how her illness was first treated as a spiritual problem:

> “my family took me to [faith-based healers]. Later, when medical tests at the hospital confirmed it was sickle cell disease, we realized it was a medical condition rather than a spiritual.” (P6)

P8’s account was the starkest. When he was told that the illness was witchcraft, he was also pressed to stop using the hospital: “If I continue to go to the hospital, I will die. Yes, it’s witchcraft, so I have to pray” (P8). By contrast, P3 described SCD simply as “a normal medical condition” (P3), and P5’s family wondered whether it ran in the family, a genetic explanation that fits what is known about the disease.

P9 was told by a faith leader that she had been bewitched. A parent believed it, and she believed it “to some point”; she repeated the laboratory tests, but “it was still SS” (P9). She was also told that she could be cured by prayer, “but I still kept on going to the hospital anyway” (P9).

P2 and P3 said that their families and communities treated SCD as normal. Both also said they rarely told anyone, and P3’s reasoning was direct: “If you didn’t say anything about yourself, how would they know or how would someone know your condition?” (P3). The absence of reported stigma in these two accounts is therefore tied to concealment (Theme 2) and to supportive families.

### Theme 2: Secrecy as armour

Eight of the nine participants limited who knew about their diagnosis. Some told no one outside the family; P5 rated her openness at “zero percent” (P5) and said she did not want “the feeling of the stigma and depression” (P5). P4 said she was “only open with very close friends. I keep it private from almost everybody to avoid discrimination” (P4). P7 gave the reason in a single line:

> “because of the stigma, then it’s difficult telling somebody that you have this condition, because all they know is that, with that condition, you are going to die. And so, and I don’t want people to know.” (P7)

P9 went furthest: “Based on my experience, I will never share it with anyone” (P9). What she feared was “The stigma and how you will be treated” (P9). P6 was the only participant who said she was not troubled by others knowing: “it has become part of me and there is nothing I can do about it to change it so why then should I keep it hidden?” (P6). P3 also took a pragmatic stance when asked about fears of exposure, saying “I don’t worry much because I didn’t steal, so if you know my condition, it’s normal” (P3), although he too shared his diagnosis only with people close to him.

### Hiding hospital admissions

Three participants went further and deliberately disguised their illness. P4 said that “I sometimes hide my hospital admissions and claim I travelled or had minor malaria instead” (P4), and P6 said she “usually” told people she had travelled (P6), and P9 said she had told her partner that she had travelled when she had been in hospital (P9). P6 also described enduring a crisis in silence in front of her partner and slipping away to hospital afterwards, so that he would not know.

### The cost of concealment

Participants who hid their condition described a heavy emotional price. P4 said that it “creates immense emotional stress and anxiety, but I have no other choice” (P4), and P6 said that it “causes significant emotional stress and anxiety because you have to bear the burden alone” (P6). P5 described the other side of the same coin. She said she felt little anxiety because nobody knew, and she expected that this would change if people found out:

> “since no one knows about it, I don’t feel any. I think if they were to be aware of what’s wrong with me, I might have the challenges” (P5)

Secrecy therefore worked as armour: it protected participants from rejection and let them take part in everyday life, but it also isolated them, kept their needs out of view of teachers and employers, and left them with no one to talk to.

### Theme 3: Love, marriage and the genotype question

Relationships were where stigma and genetic risk met most painfully. Five participants described a relationship that ended because of their diagnosis (P4, P6, P7, P8 and P9). Their reasons were both social and genetic. P6, whose partner was caring and did not carry the sickle cell gene, described the moment he changed his mind:

“the moment he saw I had sickle cell he felt I was a burden. Because he had to take me to clinic at least once every month.” (P6)

P6 added that other men had “intentionally” lied that they too had SCD in order to end a relationship (P6). P8’s girlfriend left him, and her family would not allow “their girl” to marry someone with SCD (P8). P7’s relationship ended because of genotype incompatibility. P4 said that “Almost anyone I encounter breaks up with me after finding out my condition” (P4). Rejection left a lasting mark. P4 decided not to start another relationship, and P8 said “Now I’m afraid. I don’t want to go for another rejection” (P8). P6 said that “had it not been this sickle cell disease I would have been married already” (P6).

P9 described the most recent of three such endings. She tried to hide her genotype from her last partner, but a medical check-up before a planned marriage revealed it. He did not carry the sickle cell gene, yet he ended the relationship: “The guy and his parents told me they wouldn’t allow their son to give birth to sicklers” (P9). Because he did not carry the sickle cell gene, none of their children could have had SCD, which suggests that the family’s objection rested on fear of caring for a sick child, or on a misunderstanding of inheritance, rather than on shared genetic risk. P9 drew a firm conclusion: “nobody will want to marry an SS, and I have to live with that” (P9).

### Screening for genotype compatibility

Three participants had turned genotype testing into a rule for choosing partners. P6 now insists on checking a partner’s genotype “before I accept the proposal”, and P7 said she must find someone with the AA genotype “so that I don’t give birth to sickle cell children, so that they will not be stigmatized” (P7). P5, who had not yet had a relationship, planned to ask a partner to test his genotype first. Screening was framed as protection against heartbreak and against stigma for future children, but it also narrowed the pool of possible partners.

### Fear of pregnancy and childbearing

Two women feared that pregnancy would kill them, and the fear had changed their plans. P4 wanted children but said she had been told that she would die in childbirth, and this was a thought she returned to often.

> “I will really be happy to have children but I’ve been told that when I become pregnant I will die while giving birth, and I really think of it a lot; I’m very much afraid of becoming pregnant.” (P4)

P6 said her family shared the fear, and that “for now I don’t plan on starting a family” (P6). P7 also said that thoughts of dying young still came to her. P9 had heard the same belief, that people with SCD “can’t give birth because they can die in the process” (P9), but she did not say that she feared it herself.

### Theme 4: Left behind

Loneliness was reported unevenly. P4, P8 and P9 described it as frequent: “Very often” (P4) and “A lot. Mostly indoors, I have to stay indoors” (P8). P9 preferred to stay indoors watching television “rather than go out and be looked down on” (P9). P1 felt lonely “sometimes”. P2, P3 and P6 said they did not feel lonely, and P5 described herself as an introvert who stayed in. P3 framed it as a matter of choice, saying that “if I choose to be lonely, I choose to be inside” (P3).

Most participants, including some who denied loneliness, had missed social events because of crises. P3 and P5 missed community events, P6, P7 and P9 described missed weddings, outings and gatherings, and P4 said she had missed “several family gatherings, weddings, and festive celebrations” (P4). P6 described the way a crisis can arrive without warning:

> “There are times I even finish dressing up to go, and suddenly the crisis sets in, so I had to stop and go to the hospital instead.” (P6)

### Feeling like a burden

Five participants said they felt like a burden to their families (P1, P4, P7, P8 and P9). P1 pointed to the close watch that his parents kept on him and the cost of admissions. P7 recalled that “Once your colleagues are in school, you’re always going to the hospital. That financial aspect of it, honestly, it hasn’t be easy for, especially my [parent]” (P7). P8 felt this as an adult: “at this age still your family have to pay your bills” (P8). P9 said she had been a burden to her parents as a child because she was in hospital about once a month, and they had to stay with her and pay her bills. P4’s experience was harsher. She recalled that her parents said that she “came to the family to waste their money” and called her “money burner” (P4). She also described other painful childhood experiences of neglect that are not reproduced here.

### Watching peers move ahead

Seeing peers advance while they stood still was painful for most. P7 answered with “Very bad. Very bad.” and P6 called it “very painful to cope with” (P6). P4 voiced the sense of lost opportunity most fully: “I really feel left behind in life because I believe I would have gone far if not for this sickness” (P4). P9 compared herself with former classmates: “How can my mates who I completed school with be doing well in life and I’m stuck [in this job]?” (P9). When she met some of them, they told her “You never grow” (P9). P3, P5 and P8 reacted differently: P3 said he felt nothing, P5 asked “Whom am I to blame?” (P5), and P8 said only that “It’s not easy at this moment” (P8).

## Discussion

### Principal findings

Adults with SCD in this study described a psychosocial burden that was largely hidden from others. Beliefs that people with SCD die young and are weak reached most participants, often from relatives and health workers, and shaped how they saw their future. Most responded by limiting who knew their diagnosis, and a few by disguising hospital admissions. Relationships and childbearing were sources of loss, risk and fear, and participants described loneliness, missed events, a sense of being a burden and the pain of watching peers move ahead.

### Stigma and beliefs about early death

The finding that eight of the nine participants had met the belief that people with SCD die young, and that this belief had shaped how some of them saw their future, is consistent with the discrimination, pity and internalised stigma described in Ghana and elsewhere in Africa [6,7,8]. P7’s account of growing up expecting to die before 35, and of still being unsettled as an adult by what she was told as a child, shows how long such messages last. The finding that some of these messages came from parents and health workers, and not only from the community, deserves attention, because stigma that is expected from outsiders was in these accounts coming from trusted sources. P9’s account of a relative’s remark, and of parents who stopped investing in her education because they expected her to die early, shows that the belief can change real decisions about a young person’s future. Spiritual explanations were reported by four of the nine participants, which is a smaller share than the cultural beliefs described in earlier work might suggest [6,7], but the pressure on P8 to abandon clinical care, and the claim made to P9 that prayer could cure her, show that the risk remains real.

### Concealment

Non-disclosure was the dominant response to stigma. Eight of the nine participants limited who knew their diagnosis, which matches reports that young adults in Accra chose not to disclose unless necessary [7] and that fear of disclosure was a central theme among adults in Kumasi [8]. This study adds that three participants went further and disguised hospital admissions, and that concealment cost participants emotionally. The accounts show both sides of concealment: P5 felt little anxiety because nobody knew, while P4 and P6 described it as a source of stress and anxiety. In Lagos, interviewees located stigma in the assumption that people with SCD would fail at education, work and parenthood [9], which parallels the sense of being left behind that participants here described.

### Relationships, genotype and childbearing

Relationships emerged as a particular site of harm, consistent with reports of rejection by partners and partners’ families in Accra [7] and of relationships ending after disclosure in Dar es Salaam [10]. Two features stand out. First, genotype compatibility was a reason for ending relationships and also a rule that participants applied themselves when choosing partners. A study in Ibadan found that couples with an affected child often decided in the light of faith and hope as well as information, and that many knew neither partner’s genotype beforehand [25]. Participants in the present study described the opposite pattern: knowledge led them to narrow their options and, for some, to avoid relationships. Second, the fear of dying in pregnancy was stated by two women as a reason for not having children. These beliefs may be partly mistaken or exaggerated, and they show a need for accurate, individualised genetic and reproductive counselling. P9’s partner did not carry the sickle cell gene, so none of their children could have had SCD; the family’s refusal suggests that rejection can follow from fear of caring for a sick child, or from a misunderstanding of inheritance, even when no genetic risk exists. Rejection by a partner was reported by four of the five women and by one of the four men, and fear of dying in pregnancy was voiced only by women. Four men and five women is too few to draw conclusions about gender differences, but the pattern is worth testing in a larger study.

### Implications

These findings suggest that adult SCD care should include psychological support and counselling, with accurate genetic and reproductive counselling offered before partnerships and pregnancies. Anti-stigma education should reach families, schools and health workers, since beliefs about early death reached participants from trusted people. Accessible, respectful services may reduce the need for concealment, and peer support, which participants described as almost absent, deserves evaluation.

### Strengths and limitations

The study gave adults with SCD the opportunity to describe their experiences in their own words, in a setting with little qualitative research on adult SCD. The sample included women and men, different genotypes, and a range of educational and work backgrounds. The study also has limitations. It involved nine participants from one region, and the findings cannot be generalised, although the description of participants and setting is intended to help readers judge transferability. Some participants had a health-related background, and their health knowledge and experiences of care may differ from those of other patients. Some participants gave short answers, which may reflect the sensitivity of the questions or the single-interview format. Two interviews were conducted in a local language and translated, and although a linguist checked the transcription, some nuance may have been lost. Nine interviews falls within the 9 to 17 that a systematic review found typical for saturation in relatively homogeneous samples [20], although at the lower bound of that range; the ninth interview confirmed the existing themes and added detail without requiring a new theme, and the study also draws on information power [19], but saturation is judged within these nine participants and may not hold in other settings. All participants were recruited at one hospital, so people who do not attend a clinic are not represented. Finally, the interview guide asked directly about stigma, and participants may have emphasised it.

### Conclusions

Adults with SCD in Ghana can carry a psychosocial burden that is hidden by concealment and shaped by beliefs about early death, rejection in relationships, fear of childbearing and a sense of being left behind. Adult SCD services should address these needs alongside clinical care, through counselling, genetic and reproductive counselling, anti-stigma education and respectful care. Larger and multi-site studies are needed to test these findings.

## Data Availability

All relevant data are within the paper and its Supporting Information files.

## Acknowledgments

We thank the adults who shared their experiences with us, the staff of the hospital’s adult clinic, its Research and Development Committee, the staff of the hospital that supported the pre-test, and the linguist who checked the transcripts.

## Data availability statement

The interview transcripts contain sensitive personal information about health, family and relationships, and public sharing could identify participants even after de-identification. They are therefore not posted with this preprint. The audio recordings and the remaining parts of the transcripts are not publicly available. Data requests may be sent to the corresponding author.

## Author contributions

Conceptualization: Augustine Amoah

Data curation: Augustine Amoah.

Formal analysis: Augustine Amoah, Kenneth Afful Adjei, Ba-Etilayoo Atinga, Albert Henyo

Investigation: Augustine Amoah.

Methodology: Augustine Amoah.

Project administration: Augustine Amoah.

Resources: Augustine Amoah.

Supervision: Kenneth Afful Adjei, Ba-Etilayoo Atinga, Albert Henyo.

Validation: Kenneth Afful Adjei, Ba-Etilayoo Atinga, Albert Henyo.

Visualization: Augustine Amoah, Kenneth Afful Adjei, Ba-Etilayoo Atinga, Albert Henyo.

Writing – original draft: Augustine Amoah.

Writing – review & editing: Augustine Amoah, Kenneth Afful Adjei, Ba-Etilayoo Atinga, Albert Henyo.

## References

1. Edwin AK, Edwin F, Etwire V. Controlling sickle cell disease in Ghana – ethics and options. Pan Afr Med J. 2011;10:14. doi:10.11604/pamj.2011.10.14.914

2. Paintsil V, Amuzu EX, Nyanor I, Asafo-Adjei E, Mohammed AR, et al. Establishing a sickle cell disease registry in Africa: experience from the Sickle Pan-African Research Consortium, Kumasi-Ghana. Front Genet. 2022;13:802355. doi:10.3389/fgene.2022.802355

3. Asare EV, Wilson I, Benneh-Akwasi Kuma AA, Dei-Adomakoh Y, Sey F, et al. Burden of sickle cell disease in Ghana: the Korle-Bu experience. Adv Hematol. 2018;2018:6161270. doi:10.1155/2018/6161270

4. Wonkam A, Makani J. Sickle cell disease in Africa: an urgent need for longitudinal cohort studies. Lancet Glob Health. 2019;7(10):e1310–e1311. doi:10.1016/S2214-109X(19)30364-X

5. Drahos J, Boateng-Kuffour A, Calvert M, Valentine A, Mason A, et al. Qualitative assessment of health-related quality of life impacts associated with sickle cell disease in the United States and United Kingdom. Adv Ther. 2025;42(2):863–885. doi:10.1007/s12325-024-03038-x

6. Munung NS, Treadwell M, Kamga KK, Dennis-Antwi J, Anie K, et al. Caught between pity, explicit bias, and discrimination: a qualitative study on the impact of stigma on the quality of life of persons living with sickle cell disease in three African countries. Qual Life Res. 2024;33(2):423–432. doi:10.1007/s11136-023-03533-8

7. Okoibhole LO, Ebenso B. A qualitative study on stigma experienced by young adults living with sickle cell disease in Accra, Ghana. Int Health. 2023;15(6):684–691. doi:10.1093/inthealth/ihac087

8. Buser JM, Bakari A, Seidu AA, Paintsil V, Osei-Akoto A, et al. Stigma associated with sickle cell disease in Kumasi, Ghana. J Transcult Nurs. 2021;32(6):757–764. doi:10.1177/10436596211008216

9. Ola BA, Yates SJ, Dyson SM. Living with sickle cell disease and depression in Lagos, Nigeria: a mixed methods study. Soc Sci Med. 2016;161:27–36. doi:10.1016/j.socscimed.2016.05.029

10. Mkoka DA, Nkingi R. Lived experiences of adults with sickle cell disease: a qualitative study, Dar es Salaam, Tanzania. East Afr Health Res J. 2022;6(2):189–195. doi:10.24248/eahrj.v6i2.699

11. Anim MT, Osafo J, Yirdong F. Prevalence of psychological symptoms among adults with sickle cell disease in Korle-Bu Teaching Hospital, Ghana. BMC Psychol. 2016;4:53. doi:10.1186/s40359-016-0162-z

12. Appiah R, Tutu BO, Oman ME, Ndaa P. Prevalence of positive mental health and functioning among adults with sickle cell disease in Ghana. Ghana Med J. 2020;54(4):245–252. doi:10.4314/gmj.v54i4.7

13. Adzika VA, Glozah FN, Ayim-Aboagye D, Ahorlu CSK. Socio-demographic characteristics and psychosocial consequences of sickle cell disease: the case of patients in a public hospital in Ghana. J Health Popul Nutr. 2017;36(1). doi:10.1186/s41043-017-0081-5

14. Giorgi A. The descriptive phenomenological method in psychology: a modified Husserlian approach. Pittsburgh (PA): Duquesne University Press; 2009.

15. Braun V, Clarke V. Thematic analysis. In: Cooper H, Camic PM, Long DL, Panter AT, Rindskopf D, Sher KJ, editors. APA handbook of research methods in psychology, Vol 2: research designs: quantitative, qualitative, neuropsychological,and biological. Washington (DC): American Psychological Association; 2012. p. 57–71. doi:10.1037/13620-004

16. Braun V, Clarke V. Using thematic analysis in psychology. Qual Res Psychol. 2006;3(2):77–101. doi:10.1191/1478088706qp063oa

17. Braun V, Clarke V. Reflecting on reflexive thematic analysis. Qual Res Sport Exerc Health. 2019;11(4):589–597. doi:10.1080/2159676X.2019.1628806

18. Palinkas LA, Horwitz SM, Green CA, Wisdom JP, Duan N, et al. Purposeful sampling for qualitative data collection and analysis in mixed method implementation research. Adm Policy Ment Health. 2015;42(5):533–544. doi:10.1007/s10488-013-0528-y

19. Malterud K, Siersma VD, Guassora AD. Sample size in qualitative interview studies: guided by information power. Qual Health Res. 2016;26(13):1753–1760. doi:10.1177/1049732315617444

20. Hennink M, Kaiser BN. Sample sizes for saturation in qualitative research: a systematic review of empirical tests. Soc Sci Med. 2022;292:114523. doi:10.1016/j.socscimed.2021.114523

21. Leger RR, Wagner LD, Odesina V. Stigma in adults with sickle cell disease and family members: scale development and pilot study in the USA and Nigeria. Int J Afr Nurs Sci. 2018;9:23–29.

22. Keller SD, Yang M, Treadwell MJ, Werner EM, Hassell KL. Patient reports of health outcome for adults living with sickle cell disease: development and testing of the ASCQ-Me item banks. Health Qual Life Outcomes. 2014;12:125. doi:10.1186/s12955-014-0125-0

23. Lincoln YS, Guba EG. Naturalistic inquiry. Beverly Hills (CA): SAGE Publications; 1985.

24. Birt L, Scott S, Cavers D, Campbell C, Walter F. Member checking: a tool to enhance trustworthiness or merely a nod to validation? Qual Health Res. 2016;26(13):1802–1811. doi:10.1177/1049732316654870

25. Adesola AA, Lawal JS, Akoki DM, Oyedokun AO, Agboola OE, et al. Determinants of marital decision despite sickle cell status awareness: a mixed method study. BMC Public Health. 2025;25:1824. doi:10.1186/s12889-025-23066-8

